# Effects of Topical 0.05% Cyclosporine A on Visual Recovery and Corneal Surface Regularity After Keratorefractive Lenticule Extraction: A Randomized Controlled Trial

**DOI:** 10.64898/2026.11.29.26369207

**Authors:** Hanyu Jiang, Ying Li, Yang Jiang

## Abstract

**PURPOSE:** To evaluate topical 0.05% cyclosporine A after keratorefractive lenticule extraction (KLEx) on corneal surface regularity, visual recovery, and dry eye symptoms.

**METHODS:** In this prospective randomized controlled trial, 110 KLEx patients (right eye analyzed) received standard therapy alone (control) or with 0.05% cyclosporine A twice daily for 3 months from postoperative day 1 (cyclosporine). Uncorrected distance visual acuity (UDVA), surface regularity index (SRI), Ocular Surface Disease Index (OSDI), and tear break-up time (TBUT) were assessed through 3 months.

**RESULTS:** Analysis included 103 patients. Control SRI remained above preoperative values through 3 months (all P < .001), and UDVA matched preoperative corrected distance visual acuity (CDVA). With cyclosporine, SRI was lower at 1 month (0.20 vs 0.30; P = .01) and 3 months (0.21 vs 0.29; P = .04), UDVA exceeded preoperative CDVA at 1 and 3 months (both P < .001), with higher 1-month efficacy index (1.13 vs 1.05; P = .02). At 1 month, 78% vs 59% achieved 20/16 or better UDVA (P = .051), with the excess in eyes also recovering preoperative SRI (31% vs 10%; P = .01). Overall OSDI was similar (P = .61); with TBUT ≤3 seconds, 1-week OSDI rose 6.0 vs 25.0 points (P = .002). With TBUT >3 seconds or no preoperative symptoms, OSDI was similar, yet cyclosporine lowered SRI (both P < .05) and improved vision (3-month efficacy index 1.12 vs 1.02; 1-week 20/16 or better, 61% vs 31%; both P = .02).

**CONCLUSIONS:** Adding 0.05% cyclosporine A after KLEx improves corneal surface regularity and raises UDVA above preoperative CDVA. With a stable tear film, symptoms are similar yet surface and visual benefits persist, while unstable eyes have less surgically induced worsening. Its benefit extends beyond dry eye.

## INTRODUCTION

Keratorefractive lenticule extraction (KLEx) corrects myopia by removing a stromal lenticule through a small incision.^1^ Because no flap is created, fewer corneal nerves are severed than in laser in situ keratomileusis (LASIK), and postoperative dry eye is milder.^2,3^ Early visual recovery, however, is slower after KLEx than after LASIK.^4–7^ The delay has been attributed to femtosecond laser energy and lenticule interface roughness, directing efforts to improve recovery toward laser frequency and energy settings.^4,8,9^

Although dry eye is milder than after LASIK, the ocular surface is still compromised early after KLEx. The Ocular Surface Disease Index (OSDI) rises, and at 1 month tear break-up time is shorter and tear meniscus height is lower than before surgery.^10^ The tear film and the anterior corneal surface form the first refracting surface of the eye. When the tear film breaks up, corneal higher order aberrations increase^11,12^ and visual quality declines.^13,14^ The surface regularity index (SRI) derived from corneal topography quantifies irregularity of the anterior surface. It correlates with visual acuity,^15^ is elevated in eyes with aqueous tear deficiency, and decreases after instillation of artificial tears.^16^ Ocular surface dysfunction early after surgery therefore offers another explanation for delayed visual recovery after KLEx and a target for medical treatment.

Cyclosporine suppresses ocular surface inflammation and has been studied after refractive surgery as a treatment for dry eye, with efficacy judged by symptoms, tear film measures, and corneal staining.^17–19^ After KLEx, Zhu et al^10^ started 0.05% cyclosporine 1 month after surgery in a randomized trial and found lower OSDI scores in the cyclosporine group, and Ng and Lam^20^ started 0.1% cyclosporine immediately after surgery and found less corneal staining. Neither study evaluated its effect on visual recovery or corneal surface regularity. No randomized trial has examined whether cyclosporine makes the corneal surface more regular and improves visual recovery after KLEx.

We therefore randomized patients undergoing KLEx to standard postoperative therapy alone or with 0.05% cyclosporine A eye drops for 3 months from the first postoperative day. Visual acuity, SRI, OSDI, and tear film measures were assessed before surgery and at 1 week, 1 month, and 3 months. Changes from preoperative values in the control group show the effect of KLEx under standard therapy, and randomized comparisons between groups show the added effect of cyclosporine. We tested whether KLEx leaves the corneal surface less regular than before surgery, whether cyclosporine improves surface and visual recovery, and whether these benefits extend to patients without preoperative tear film instability or dry eye symptoms.

## PATIENTS AND METHODS

### Study Design and Participants

This single-center, parallel-group, prospective randomized controlled trial (Chinese Clinical Trial Registry, ChiCTR2400084341) was approved by the Ethics Committee of Peking Union Medical College Hospital (approval No. I-24PJ0096) and adhered to the tenets of the Declaration of Helsinki. Written informed consent was obtained from all participants. Patients scheduled for KLEx for myopia or myopic astigmatism were enrolled between May 2024 and April 2026. Exclusion criteria were active disease or trauma of the eyelids, cornea, or ocular surface; glaucoma; allergy to the study medication; severe systemic disease; and pregnancy or lactation. Patients were randomly assigned to the cyclosporine group or the control group using a computer-generated random number table. The right eye of each patient was analyzed.

### Surgery and Postoperative Treatment

All procedures were performed by the same surgeon using the small incision lenticule extraction (SMILE) technique with the VisuMax femtosecond laser (Carl Zeiss Meditec AG). After surgery, both groups received tobramycin 0.3%–dexamethasone 0.1% eye drops four times daily for 1 week, deproteinized calf blood extract eye gel once nightly for 1 week, and 0.1% sodium hyaluronate eye drops four times daily for 3 months. The cyclosporine group also received 0.05% cyclosporine A eye drops twice daily for 3 months, starting on the first postoperative day. The control group received no additional medication.

### Examinations and Outcome Measures

Examinations were performed preoperatively and at 1 week, 1 month, and 3 months after surgery. Corrected distance visual acuity (CDVA) was recorded preoperatively and uncorrected distance visual acuity (UDVA) postoperatively. Both were recorded in decimal notation and converted to logMAR for analysis; decimal acuity of 1.0 corresponds to 20/20 and 1.2 to approximately 20/16. Visual outcomes were reported using the standard graphs for refractive surgery.^21^ The efficacy index was the ratio of postoperative decimal UDVA to preoperative decimal CDVA.

SRI and the surface asymmetry index (SAI) were measured with a corneal topographer (TMS-4N; Tomey Corporation). Recovery of surface regularity was defined as a postoperative SRI at or below the preoperative value. Dry eye symptoms were assessed with the OSDI questionnaire, which is scored from 0 to 100, with higher scores indicating more severe symptoms.^22^ Tear film and ocular surface examinations comprised tear break-up time (TBUT), the Schirmer test, and corneal fluorescein staining graded on the modified Oxford scale (0 to 5).^23^ Tear matrix metalloproteinase-9 (MMP-9) was measured by enzyme-linked immunosorbent assay preoperatively and at 1 week in tears collected on Schirmer strips. Intraocular pressure was measured and adverse events were recorded at each visit.

### Statistical Analysis

Patients were analyzed according to randomized group, and all patients with at least one postoperative visit were included. Changes from preoperative values within each group are reported as mean changes with 95% CIs and were assessed using the paired t test. Continuous outcomes were compared between groups using mixed models for repeated measures with treatment group, visit, and their interaction as fixed effects and visit-specific adjustment for the preoperative value. Between-group differences at each visit and averaged over the three postoperative visits are reported with 95% CIs. Proportions were compared using the chi-square test or Fisher exact test, and differences in proportions are reported in percentage points with Newcombe 95% CIs. The efficacy index and intraocular pressure at each visit were compared using the Welch t test, and MMP-9 using the Mann–Whitney U test. Whether the treatment effect varied with preoperative TBUT was tested using the interaction between group and preoperative TBUT, entered as a category (≤3 vs >3 seconds) or as a continuous variable. Absence of preoperative dry eye symptoms was defined as an OSDI score below 13.^24^ A two-sided P value less than .05 was considered statistically significant. Analyses were performed in Python using statsmodels and SciPy.

## RESULTS

### Participants

A total of 110 patients were randomized to the cyclosporine group (n = 56) or the control group (n = 54), and 103 completed at least one postoperative visit and were included in the analysis (Figure A). Follow-up was completed by 52 and 51 patients at 1 week, 49 and 49 at 1 month, and 44 and 46 at 3 months, respectively. Patients were 17 to 45 years of age; baseline characteristics are shown in Table 1.

**Table 1.** Preoperative Characteristics of the Patients.

| **Characteristic** | **Cyclosporine<br>(n = 56)** | **Control<br>(n = 54)** |
|---|---|---|
| Age (years) | 30.4 ± 5.9 | 29.8 ± 6.2 |
| Female sex, No. (%) | 44 (78.6) | 42 (77.8) |
| Sphere (D) | −4.63 ± 1.81 | −4.95 ± 1.87 |
| Cylinder (D) | −0.89 ± 0.56 | −0.89 ± 0.57 |
| Spherical equivalent (D) | −5.25 ± 1.78 | −5.45 ± 1.91 |
| CDVA (logMAR; Snellen equivalent) | −0.019 ± 0.040 (20/19) | −0.028 ± 0.042 (20/19) |
| SRI | 0.11 ± 0.12 | 0.11 ± 0.10 |
| SAI | 0.30 ± 0.13 | 0.28 ± 0.10 |
| OSDI score | 18.3 ± 19.5 | 12.8 ± 16.2 |
| OSDI score <13, No. (%) | 32 (57.1) | 37 (68.5) |
| TBUT (seconds) | 4.3 ± 1.9 | 4.4 ± 1.8 |
| TBUT ≤3 seconds, No. (%) | 22 (39.3) | 16 (29.6) |
| Schirmer test (mm) | 10.5 ± 6.2 | 11.5 ± 7.2 |
| Corneal staining score | 0.39 ± 0.73 | 0.22 ± 0.69 |
| IOP (mm Hg) | 16.5 ± 2.9 | 17.1 ± 3.0 |

Values are mean ± SD or No. (%). All randomized patients contributed one right eye. Cylinder and spherical equivalent: n = 51/50 (cyclosporine/control); other characteristics: n = 56/54.
Parentheses after mean logMAR CDVA give the approximate Snellen equivalent.
CDVA = corrected distance visual acuity; D = diopters; IOP = intraocular pressure; logMAR = logarithm of the minimum angle of resolution; OSDI = Ocular Surface Disease Index; SAI = surface asymmetry index; SD = standard deviation; SRI = surface regularity index; TBUT = tear break-up time.

### Changes From Preoperative Values

In the control group, SRI was higher than preoperatively by 0.16 at 1 week, 0.18 at 1 month, and 0.17 at 3 months (all P < .001; Figure 1). OSDI was 11.6 points higher at 1 week (P < .001) and 7.4 points higher at 1 month (P = .02), and did not differ from the preoperative score at 3 months (P = .17). The corneal staining score increased at 1 month (0.31; P = .04), whereas TBUT and Schirmer test values did not change at any visit. Postoperative UDVA did not differ from preoperative CDVA at any visit (all P > .09; Table 2).

**Figure 1.**
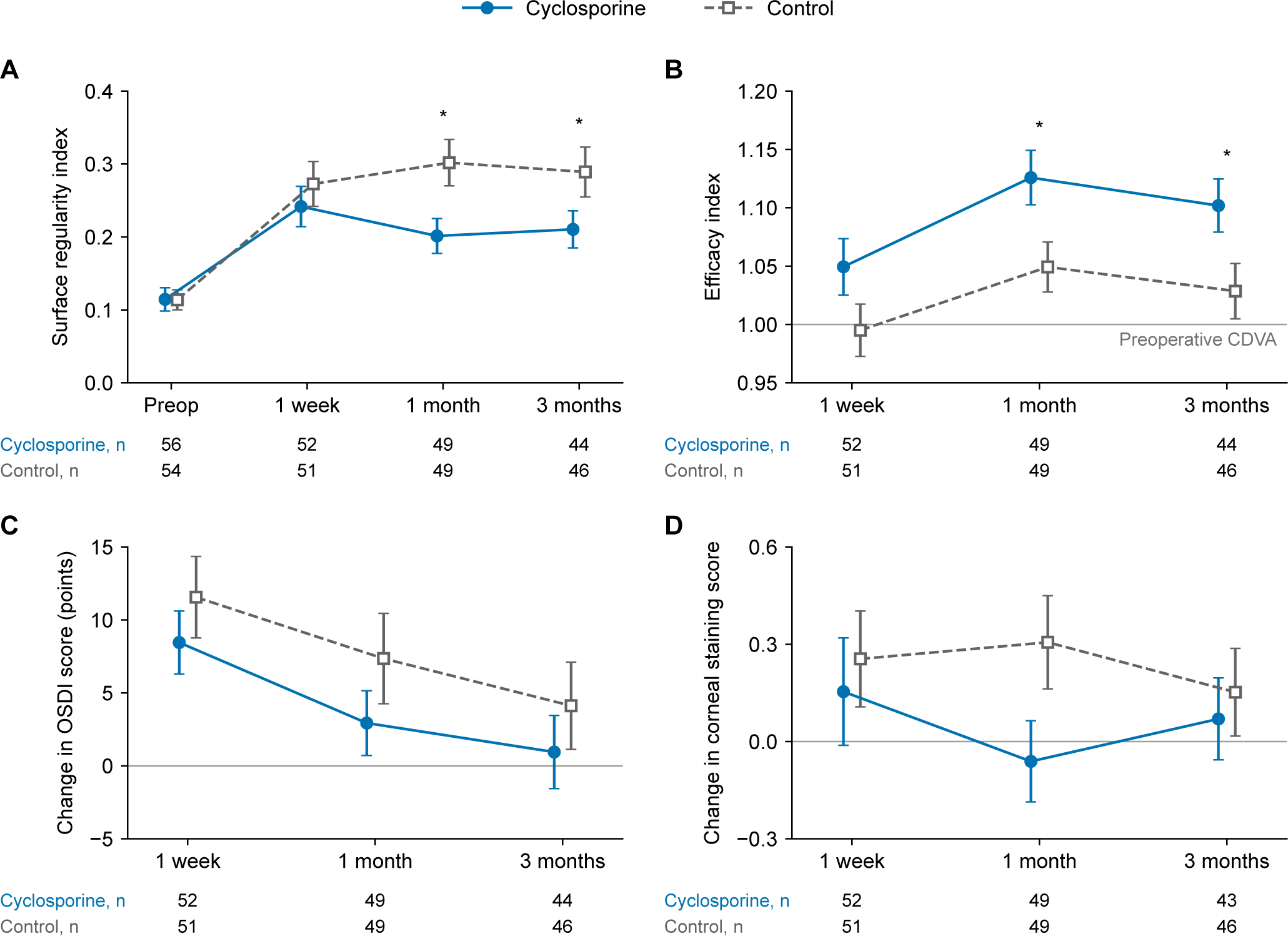
Course after keratorefractive lenticule extraction in the cyclosporine and control groups. (A) Surface regularity index (SRI). (B) Efficacy index, calculated as postoperative decimal uncorrected distance visual acuity divided by preoperative decimal corrected distance visual acuity (CDVA); the horizontal line at 1.0 indicates preoperative CDVA. (C) Change from the preoperative value in Ocular Surface Disease Index (OSDI) score. (D) Change from the preoperative value in corneal staining score. Values are mean ± standard error. The numbers of eyes at each visit are given below each panel. *P < .05 between groups (mixed model for repeated measures in A, C, and D; Welch t test in B).

**Table 2.** Changes From Preoperative Values After Keratorefractive Lenticule Extraction.

|  | **Cyclosporine** |  | **Control** |  |
| **Outcome / Visit** | **Mean Change (95% CI)** | **P** | **Mean Change (95% CI)** | **P** |
|---|---|---|---|---|
| **SRI** |  |  |  |  |
| 1 week | +0.130 (0.070 to 0.189) | < .001 | +0.158 (0.098 to 0.218) | < .001 |
| 1 month | +0.088 (0.039 to 0.138) | < .001 | +0.185 (0.122 to 0.247) | < .001 |
| 3 months | +0.099 (0.045 to 0.153) | < .001 | +0.169 (0.095 to 0.244) | < .001 |
| **Postoperative UDVA minus preoperative CDVA (logMAR)** |  |  |  |  |
| 1 week | −0.015 (−0.035 to 0.005) | .140 | +0.008 (−0.012 to 0.027) | .440 |
| 1 month | −0.047 (−0.066 to −0.028) | < .001 | −0.016 (−0.035 to 0.003) | .095 |
| 3 months | −0.038 (−0.056 to −0.020) | < .001 | −0.007 (−0.028 to 0.014) | .507 |
| **SAI** |  |  |  |  |
| 1 week | +0.122 (0.061 to 0.182) | < .001 | +0.237 (0.150 to 0.324) | < .001 |
| 1 month | +0.137 (0.076 to 0.197) | < .001 | +0.208 (0.139 to 0.278) | < .001 |
| 3 months | +0.154 (0.086 to 0.221) | < .001 | +0.181 (0.105 to 0.256) | < .001 |
|  | **Cyclosporine** |  | **Control** |  |
| **Outcome / Visit** | **Mean Change (95% CI)** | **P** | **Mean Change (95% CI)** | **P** |
| **OSDI score** |  |  |  |  |
| 1 week | +8.5 (4.1 to 12.8) | < .001 | +11.6 (6.0 to 17.2) | < .001 |
| 1 month | +2.9 (−1.5 to 7.4) | .193 | +7.4 (1.1 to 13.6) | .022 |
| 3 months | +0.9 (−4.1 to 6.0) | .708 | +4.1 (−1.9 to 10.1) | .175 |
| **TBUT (seconds)** |  |  |  |  |
| 1 week | +0.25 (−0.44 to 0.94) | .468 | +0.27 (−0.37 to 0.92) | .400 |
| 1 month | 0.00 (−0.75 to 0.75) | 1.000 | −0.39 (−1.10 to 0.33) | .281 |
| 3 months | +0.49 (−0.20 to 1.18) | .160 | −0.39 (−1.07 to 0.29) | .252 |
| **Schirmer test (mm)** |  |  |  |  |
| 1 week | +0.23 (−1.75 to 2.21) | .816 | −0.41 (−2.27 to 1.44) | .658 |
| 1 month | +1.92 (−0.40 to 4.23) | .102 | −0.29 (−2.48 to 1.91) | .794 |
| 3 months | +1.55 (−0.85 to 3.94) | .200 | −0.39 (−3.12 to 2.34) | .774 |
|  | **Cyclosporine** |  | **Control** |  |
| **Outcome / Visit** | **Mean Change (95% CI)** | **P** | **Mean Change (95% CI)** | **P** |
| **Corneal staining score** |  |  |  |  |
| 1 week | +0.15 (−0.18 to 0.49) | .357 | +0.25 (−0.04 to 0.55) | .091 |
| 1 month | −0.06 (−0.31 to 0.19) | .627 | +0.31 (0.02 to 0.59) | .038 |
| 3 months | +0.07 (−0.19 to 0.32) | .583 | +0.15 (−0.12 to 0.42) | .267 |

Values are the mean within-eye postoperative minus preoperative change (95% CI). P values are from paired t tests comparing each group with its own preoperative value.
Numbers of eyes (cyclosporine/control) were 52/51 at 1 week, 49/49 at 1 month, and 44/46 at 3 months, except for the Schirmer test at 1 month (48/49) and TBUT and corneal staining at 3 months (43/46). Each patient contributed one right eye.
For visual acuity, postoperative UDVA is compared with preoperative CDVA; a negative change indicates better postoperative acuity. Changes in logMAR are differences, not absolute acuities.
CDVA = corrected distance visual acuity; CI = confidence interval; logMAR = logarithm of the minimum angle of resolution; OSDI = Ocular Surface Disease Index; SAI = surface asymmetry index; SRI = surface regularity index; TBUT = tear break-up time; UDVA = uncorrected distance visual acuity.

In the cyclosporine group, SRI was also higher than preoperatively, by 0.09 at 1 month and 0.10 at 3 months (both P < .001). OSDI was 8.5 points higher at 1 week (P < .001) and no longer differed from the preoperative score at 1 month (P = .19). The corneal staining score did not change. UDVA was better than preoperative CDVA at 1 month and 3 months (−0.047 and −0.038 logMAR, respectively; both P < .001).

### Corneal Surface Regularity

At 1 month, SRI was 0.20 ± 0.17 in the cyclosporine group and 0.30 ± 0.22 in the control group, a baseline-adjusted difference of −0.099 (95% CI: −0.175 to −0.023; P = .01; Figure 1A). At 3 months the difference was −0.087 (95% CI: −0.171 to −0.003; P = .04), and averaged over the three visits it was

−0.072 (95% CI: −0.131 to −0.013; P = .02; Table 3). At 1 month, SRI was at or below its preoperative value in 39% of eyes in the cyclosporine group and 18% in the control group (P = .03; Figure 3, Table 4). SAI did not differ between groups (P = .16).

**Table 3.**
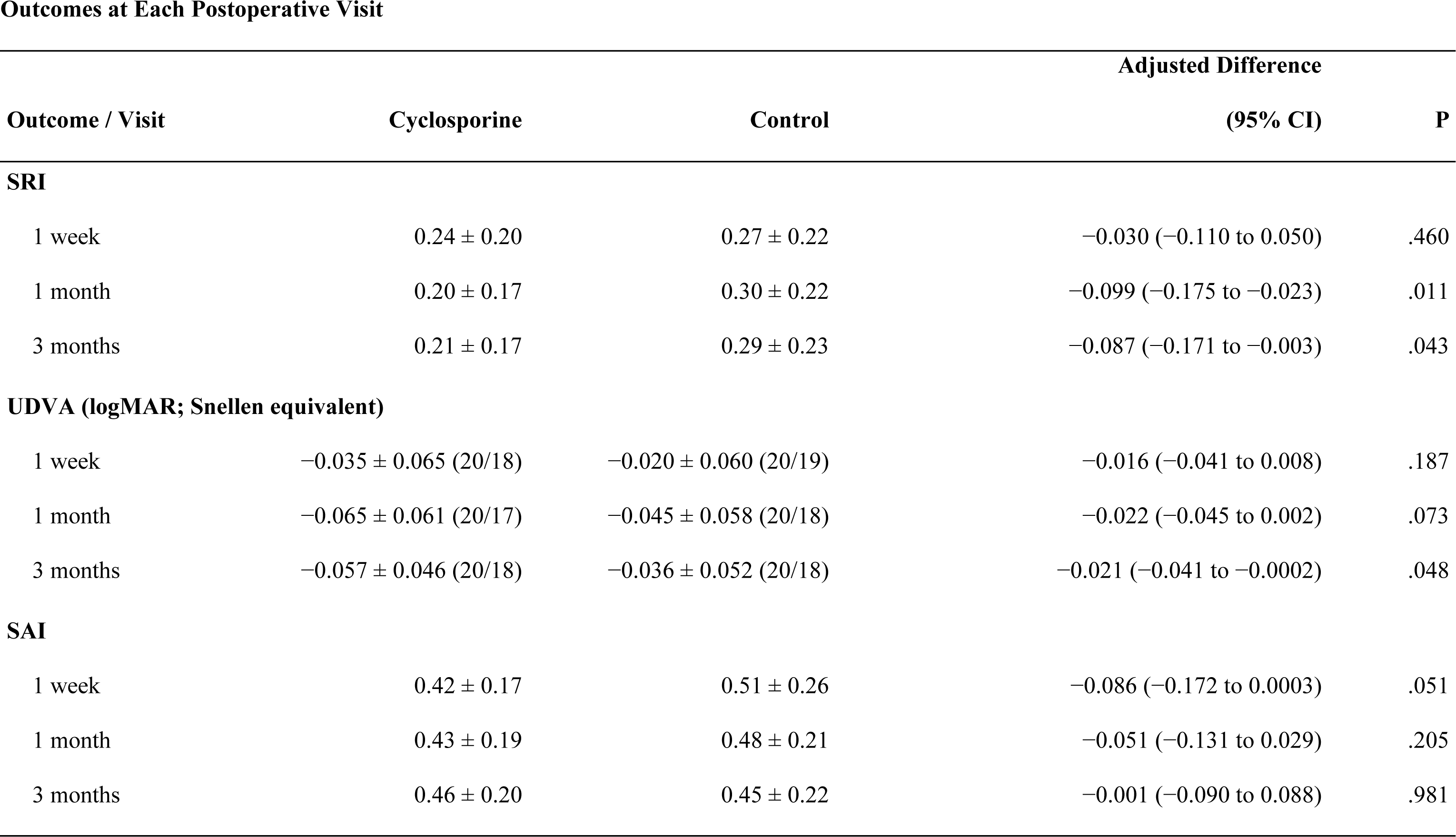
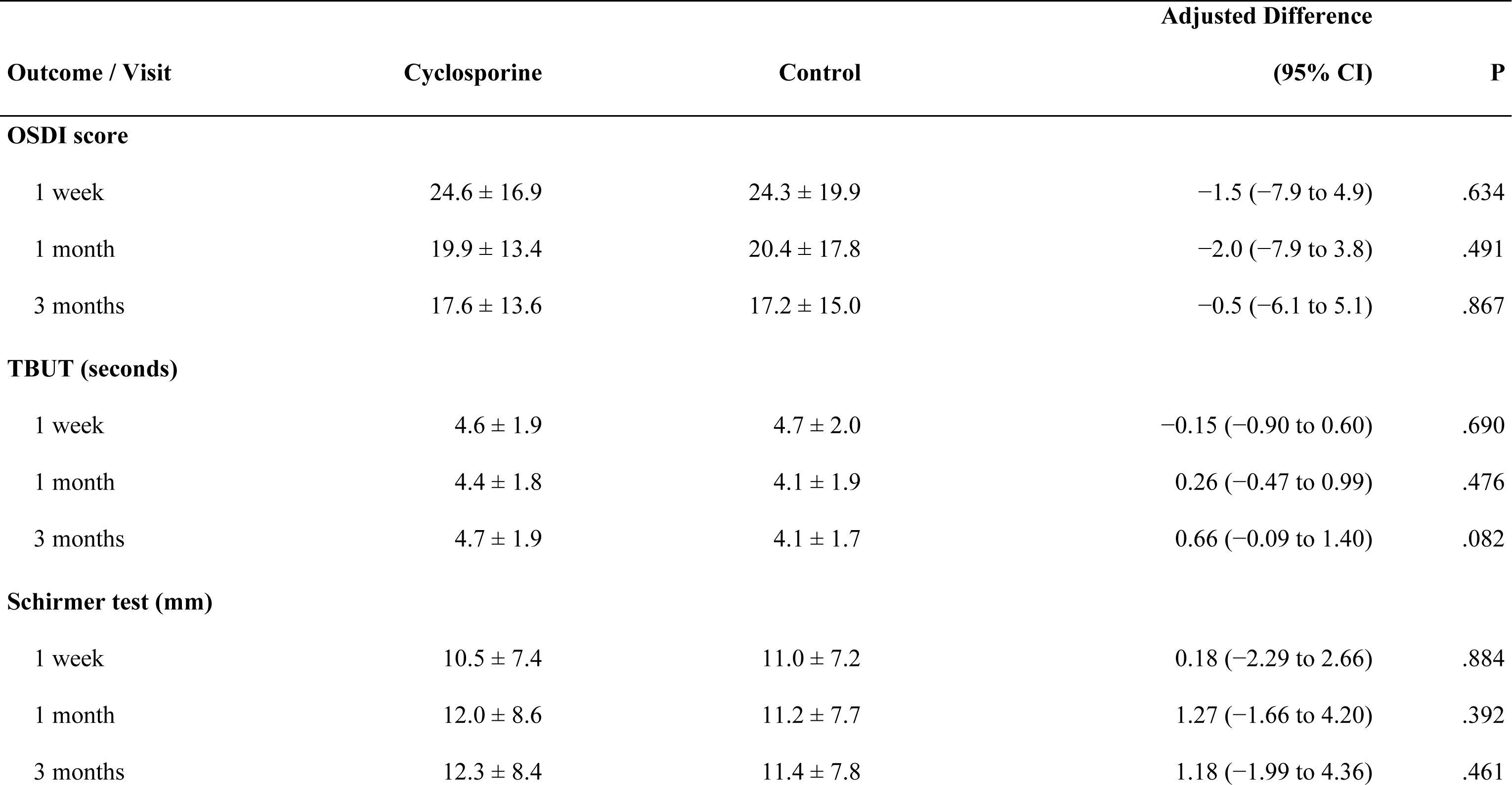
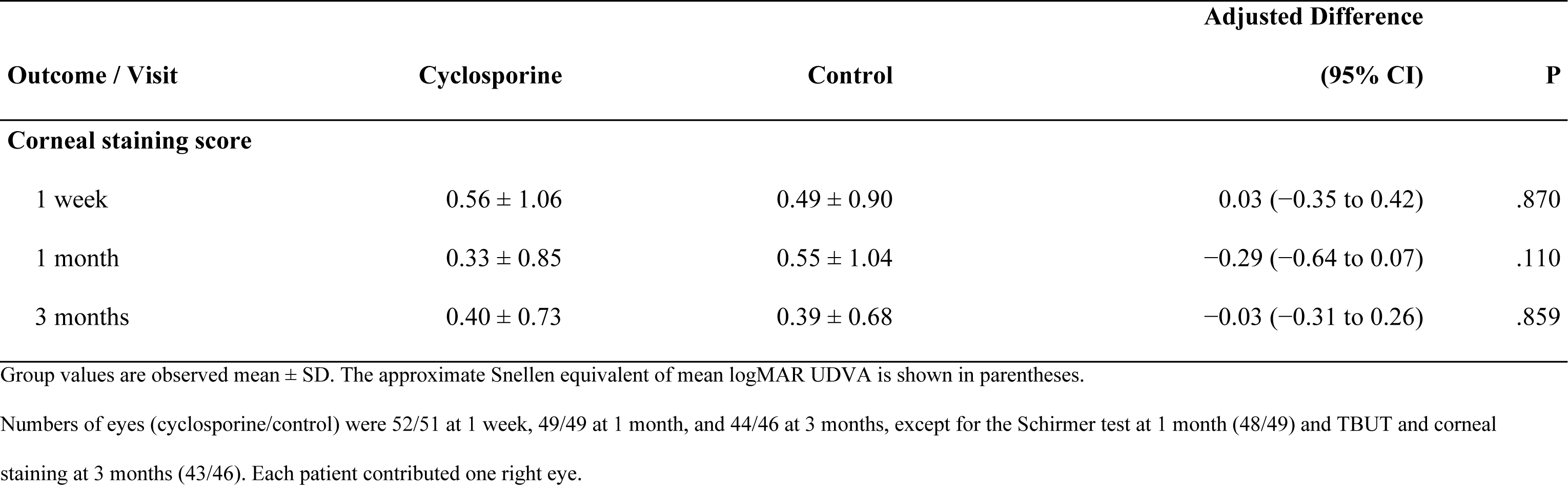
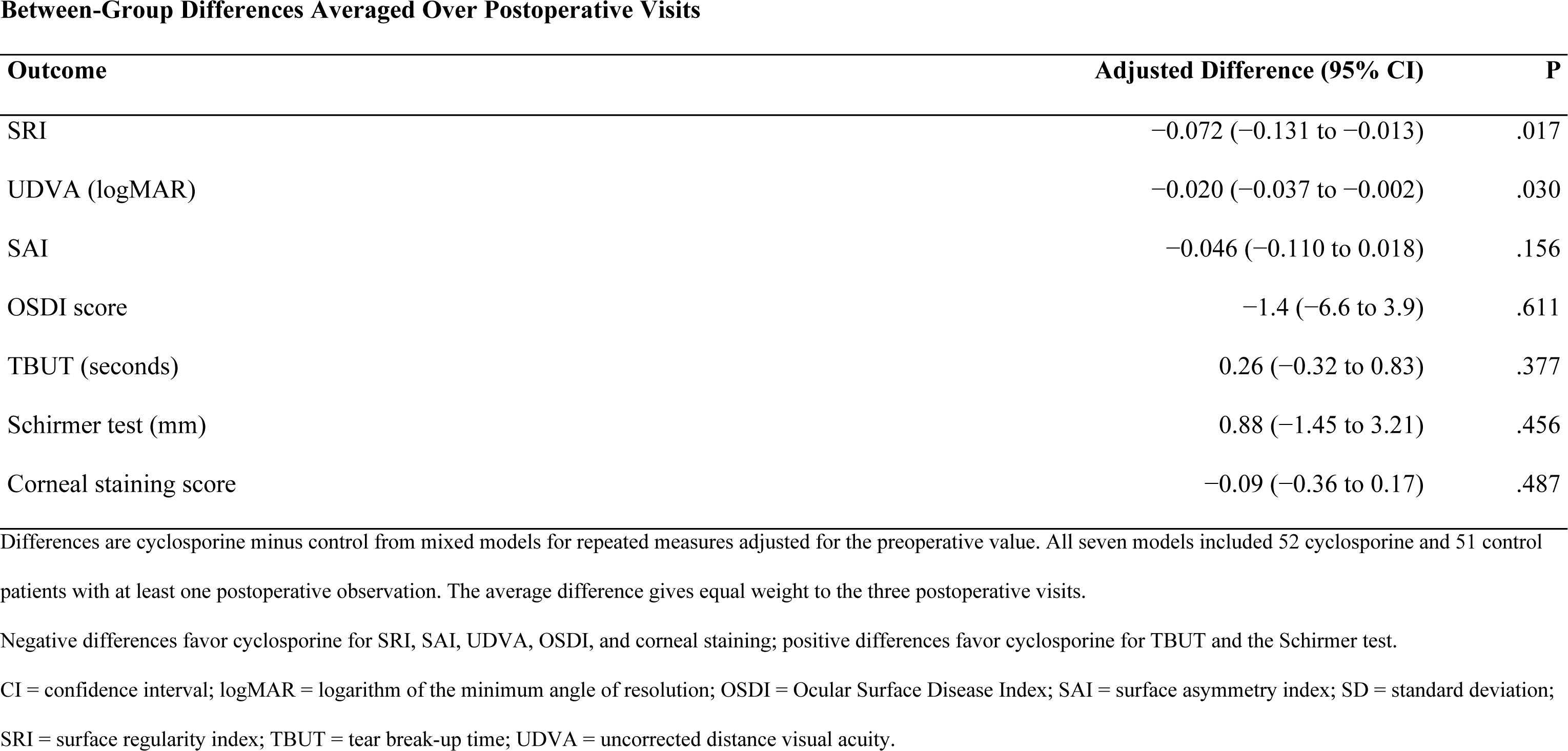
Postoperative Ocular Surface and Visual Outcomes.

| **Outcome / Visit** | **Cyclosporine** | **Control** | **Adjusted Difference (95% CI)** | **P** |
|---|---|---|---|---|
| **SRI** |  |  |  |  |
| 1 week | 0.24 ± 0.20 | 0.27 ± 0.22 | −0.030 (−0.110 to 0.050) | .460 |
| 1 month | 0.20 ± 0.17 | 0.30 ± 0.22 | −0.099 (−0.175 to −0.023) | .011 |
| 3 months | 0.21 ± 0.17 | 0.29 ± 0.23 | −0.087 (−0.171 to −0.003) | .043 |
| **UDVA (logMAR; Snellen equivalent)** |  |  |  |  |
| 1 week | −0.035 ± 0.065 (20/18) | −0.020 ± 0.060 (20/19) | −0.016 (−0.041 to 0.008) | .187 |
| 1 month | −0.065 ± 0.061 (20/17) | −0.045 ± 0.058 (20/18) | −0.022 (−0.045 to 0.002) | .073 |
| 3 months | −0.057 ± 0.046 (20/18) | −0.036 ± 0.052 (20/18) | −0.021 (−0.041 to −0.0002) | .048 |
| **SAI** |  |  |  |  |
| 1 week | 0.42 ± 0.17 | 0.51 ± 0.26 | −0.086 (−0.172 to 0.0003) | .051 |
| 1 month | 0.43 ± 0.19 | 0.48 ± 0.21 | −0.051 (−0.131 to 0.029) | .205 |
| 3 months | 0.46 ± 0.20 | 0.45 ± 0.22 | −0.001 (−0.090 to 0.088) | .981 |
| **Outcome / Visit** | **Cyclosporine** | **Control** | **Adjusted Difference (95% CI)** | **P** |
| **OSDI score** |  |  |  |  |
| 1 week | 24.6 ± 16.9 | 24.3 ± 19.9 | −1.5 (−7.9 to 4.9) | .634 |
| 1 month | 19.9 ± 13.4 | 20.4 ± 17.8 | −2.0 (−7.9 to 3.8) | .491 |
| 3 months | 17.6 ± 13.6 | 17.2 ± 15.0 | −0.5 (−6.1 to 5.1) | .867 |
| **TBUT (seconds)** |  |  |  |  |
| 1 week | 4.6 ± 1.9 | 4.7 ± 2.0 | −0.15 (−0.90 to 0.60) | .690 |
| 1 month | 4.4 ± 1.8 | 4.1 ± 1.9 | 0.26 (−0.47 to 0.99) | .476 |
| 3 months | 4.7 ± 1.9 | 4.1 ± 1.7 | 0.66 (−0.09 to 1.40) | .082 |
| **Schirmer test (mm)** |  |  |  |  |
| 1 week | 10.5 ± 7.4 | 11.0 ± 7.2 | 0.18 (−2.29 to 2.66) | .884 |
| 1 month | 12.0 ± 8.6 | 11.2 ± 7.7 | 1.27 (−1.66 to 4.20) | .392 |
| 3 months | 12.3 ± 8.4 | 11.4 ± 7.8 | 1.18 (−1.99 to 4.36) | .461 |
| **Outcome / Visit** | **Cyclosporine** | **Control** | **Adjusted Difference (95% CI)** | **P** |
| **Corneal staining score** |  |  |  |  |
| 1 week | 0.56 ± 1.06 | 0.49 ± 0.90 | 0.03 (−0.35 to 0.42) | .870 |
| 1 month | 0.33 ± 0.85 | 0.55 ± 1.04 | −0.29 (−0.64 to 0.07) | .110 |
| 3 months | 0.40 ± 0.73 | 0.39 ± 0.68 | −0.03 (−0.31 to 0.26) | .859 |
| **Between-Group Differences Averaged Over Postoperative Visits** |  |  |  |  |
| **Outcome** |  |  | **Adjusted Difference (95% CI)** | **P** |
| SRI |  |  | −0.072 (−0.131 to −0.013) | .017 |
| UDVA (logMAR) |  |  | −0.020 (−0.037 to −0.002) | .030 |
| SAI |  |  | −0.046 (−0.110 to 0.018) | .156 |
| OSDI score |  |  | −1.4 (−6.6 to 3.9) | .611 |
| TBUT (seconds) |  |  | 0.26 (−0.32 to 0.83) | .377 |
| Schirmer test (mm) |  |  | 0.88 (−1.45 to 3.21) | .456 |
| Corneal staining score |  |  | −0.09 (−0.36 to 0.17) | .487 |

Group values are observed mean ± SD. The approximate Snellen equivalent of mean logMAR UDVA is shown in parentheses.
Numbers of eyes (cyclosporine/control) were 52/51 at 1 week, 49/49 at 1 month, and 44/46 at 3 months, except for the Schirmer test at 1 month (48/49) and TBUT and corneal staining at 3 months (43/46). Each patient contributed one right eye.
Differences are cyclosporine minus control from mixed models for repeated measures adjusted for the preoperative value. All seven models included 52 cyclosporine and 51 control patients with at least one postoperative observation. The average difference gives equal weight to the three postoperative visits.
Negative differences favor cyclosporine for SRI, SAI, UDVA, OSDI, and corneal staining; positive differences favor cyclosporine for TBUT and the Schirmer test.
CI = confidence interval; logMAR = logarithm of the minimum angle of resolution; OSDI = Ocular Surface Disease Index; SAI = surface asymmetry index; SD = standard deviation; SRI = surface regularity index; TBUT = tear break-up time; UDVA = uncorrected distance visual acuity.

**Table 4.** Visual Acuity Outcomes and Recovery of Corneal Surface Regularity.

| **Efficacy Index** |  |  |  |  |
| **Visit** | **Cyclosporine** | **Control** | **Difference (95% CI)** | **P** |
|---|---|---|---|---|
| 1 week | 1.05 ± 0.17 | 1.00 ± 0.16 | 0.054 (−0.011 to 0.120) | .101 |
| 1 month | 1.13 ± 0.16 | 1.05 ± 0.15 | 0.077 (0.014 to 0.139) | .018 |
| 3 months | 1.10 ± 0.15 | 1.03 ± 0.16 | 0.073 (0.008 to 0.139) | .029 |
| **Visual Acuity and Surface Recovery** |  |  |  |  |
| **Outcome / Visit** | **Cyclosporine<br>No./Total (%)** | **Control<br>No./Total (%)** | **Difference, Percentage<br>Points (95% CI)** | **P** |
| **UDVA 20/20 or better** |  |  |  |  |
| 1 week | 46/52 (88.5) | 45/51 (88.2) | 0.2 (−12.8 to 13.4) | .971 |
| 1 month | 48/49 (98.0) | 46/49 (93.9) | 4.1 (−5.5 to 14.6) | .617 |
| 3 months | 44/44 (100.0) | 44/46 (95.7) | 4.3 (−4.3 to 14.5) | .495 |
| **Outcome / Visit** | **Cyclosporine<br>No./Total (%)** | **Control<br>No./Total (%)** | **Difference, Percentage<br>Points (95% CI)** | **P** |
| **UDVA 20/16 or better** |  |  |  |  |
| 1 week | 28/52 (53.8) | 19/51 (37.3) | 16.6 (−2.5 to 34.1) | .091 |
| 1 month | 38/49 (77.6) | 29/49 (59.2) | 18.4 (−0.05 to 35.2) | .051 |
| 3 months | 29/44 (65.9) | 22/46 (47.8) | 18.1 (−2.3 to 36.4) | .084 |
| **SRI at or below the preoperative value** |  |  |  |  |
| 1 week | 18/52 (34.6) | 13/51 (25.5) | 9.1 (−8.5 to 26.0) | .313 |
| 1 month | 19/49 (38.8) | 9/49 (18.4) | 20.4 (2.5 to 36.7) | .025 |
| 3 months | 16/44 (36.4) | 13/46 (28.3) | 8.1 (−10.9 to 26.5) | .411 |
| **UDVA 20/16 or better and SRI at or below the preoperative value** |  |  |  |  |
| 1 week | 10/52 (19.2) | 5/51 (9.8) | 9.4 (−4.6 to 23.3) | .175 |
| 1 month | 15/49 (30.6) | 5/49 (10.2) | 20.4 (4.4 to 35.5) | .012 |
| 3 months | 8/44 (18.2) | 5/46 (10.9) | 7.3 (−7.6 to 22.4) | .324 |

Values are mean ± SD. The efficacy index is postoperative decimal UDVA divided by preoperative decimal CDVA. Differences are cyclosporine minus control from Welch t tests. Numbers of eyes were 52/51, 49/49, and 44/46 at 1 week, 1 month, and 3 months, respectively.
Differences are cyclosporine minus control in percentage points, with Newcombe 95% CIs. P values are from Pearson chi-square tests when all expected cell counts were at least 5 and otherwise from Fisher exact tests. Decimal acuity of 1.0 corresponds to 20/20 and 1.2 to approximately 20/16. Each endpoint uses its observed denominator; the combined endpoint requires both visual acuity and SRI.
CDVA = corrected distance visual acuity; CI = confidence interval; SD = standard deviation; SRI = surface regularity index; UDVA = uncorrected distance visual acuity.

### Visual Acuity

At 1 month, UDVA of 20/16 or better was achieved in 78% of eyes in the cyclosporine group and 59% in the control group (difference 18 percentage points, 95% CI: 0 to 35; P = .051); 98% and 94%, respectively, achieved 20/20 or better (Figure 2, Table 4); the standard graphs at 3 months are shown in Figure B. The efficacy index was 1.13 ± 0.16 versus 1.05 ± 0.15 at 1 month (P = .02) and 1.10 ± 0.15 versus 1.03 ± 0.16 at 3 months (P = .03; Figure 1B, Table 4). UDVA was also better with cyclosporine across the three postoperative visits (adjusted difference −0.020 logMAR, 95% CI: −0.037 to −0.002; P = .03; Table 3).

**Figure 2.**
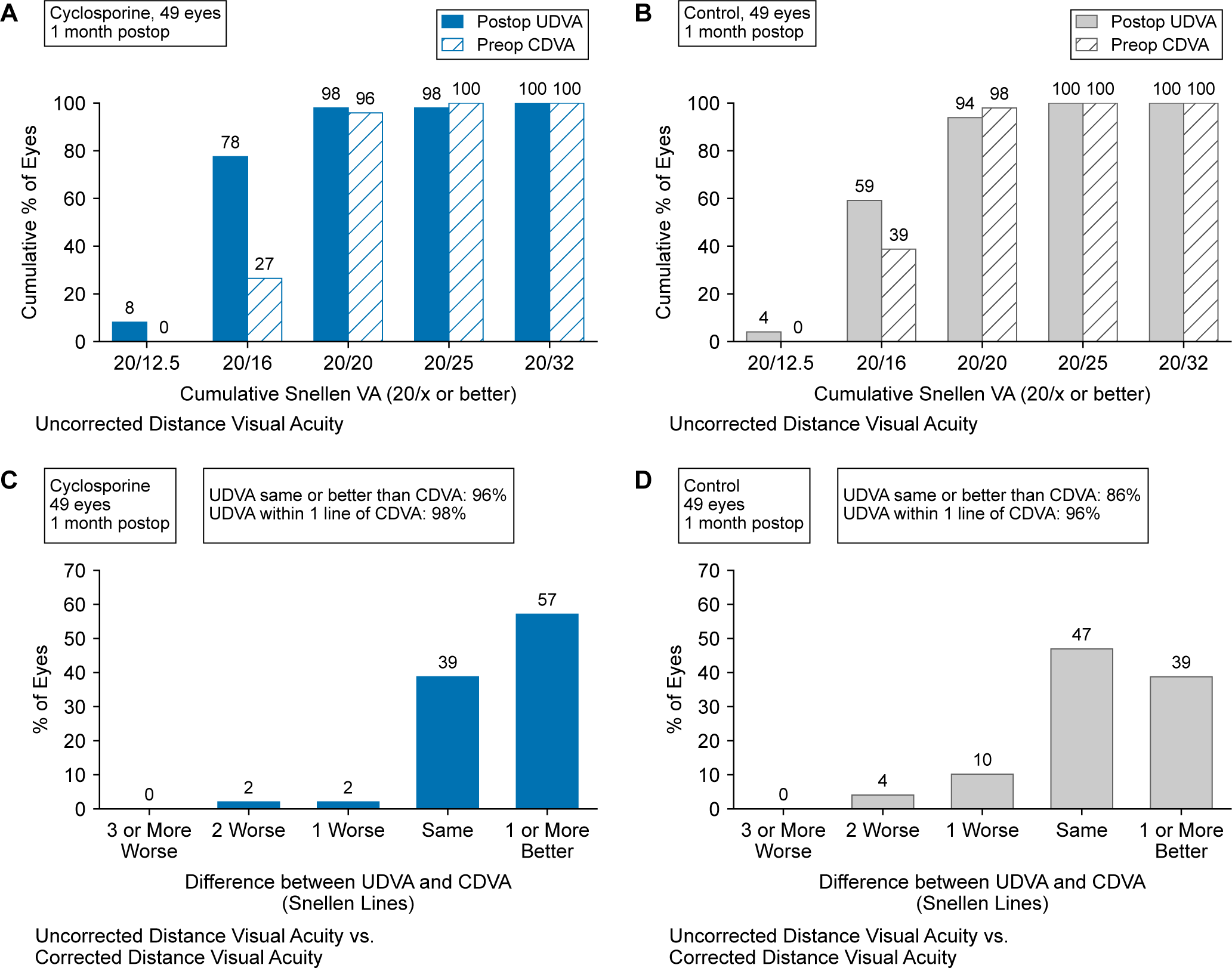
Standard graphs for refractive surgery at 1 month. (A, B) Cumulative postoperative uncorrected distance visual acuity (UDVA) and preoperative corrected distance visual acuity (CDVA) in the (A) cyclosporine and (B) control groups. (C, D) Difference between postoperative UDVA and preoperative CDVA in Snellen lines in the (C) cyclosporine and (D) control groups.

When eyes were classified by whether SRI was at or below its preoperative value, 47% in the cyclosporine group and 49% in the control group reached UDVA of 20/16 or better without recovery of SRI at 1 month. The proportion with both UDVA of 20/16 or better and recovery of SRI was 31% versus 10% (difference 20 percentage points, 95% CI: 4 to 35; P = .01; Figure 3, Table 4).

**Figure 3.**
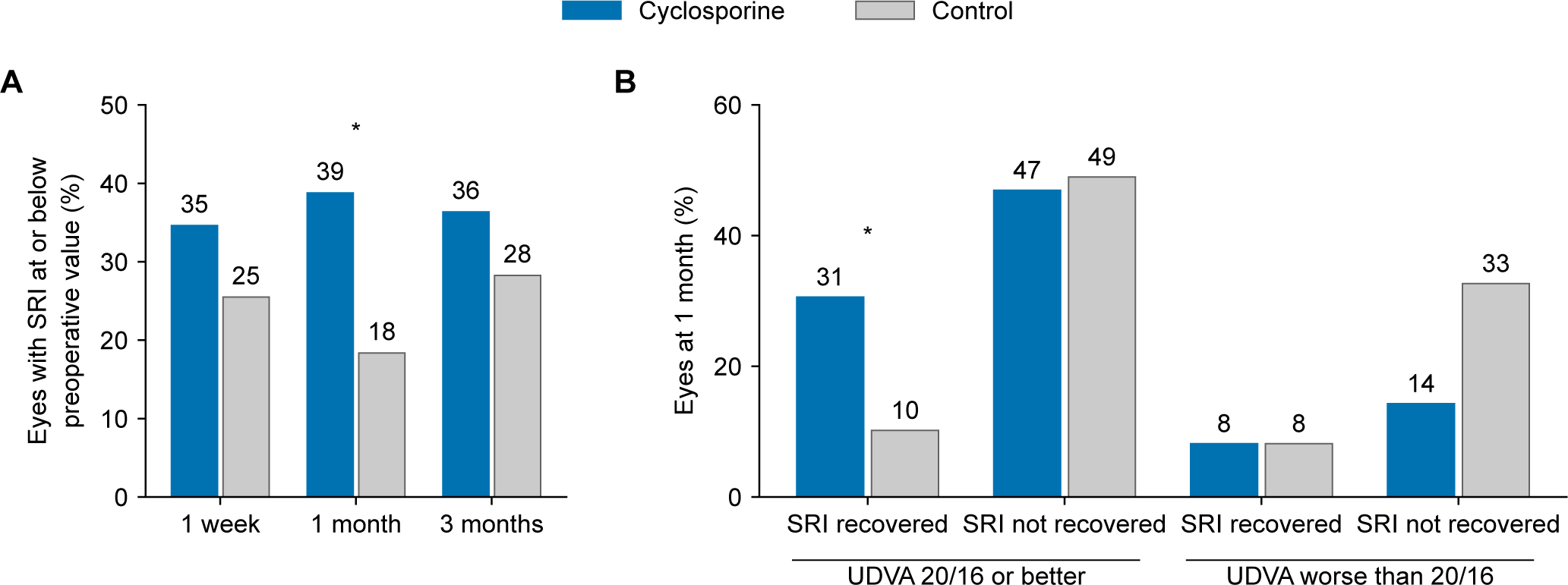
Recovery of corneal surface regularity and visual acuity. (A) Proportion of eyes with surface regularity index (SRI) at or below its preoperative value at each visit (cyclosporine and control groups: 52 and 51 eyes at 1 week, 49 and 49 at 1 month, and 44 and 46 at 3 months). (B) Eyes at 1 month (49 in each group) classified by uncorrected distance visual acuity (20/16 or better or worse than 20/16) and by whether SRI had recovered to its preoperative value. *P < .05 between groups (chi-square test); in B, the comparison is for eyes with visual acuity of 20/16 or better and recovered SRI.

### Dry Eye Symptoms and Tear Film

In the overall population, OSDI did not differ between groups (difference averaged over the three visits −1.4 points, 95% CI: −6.6 to 3.9; P = .61), nor did TBUT, the Schirmer test, or corneal staining (Table 3). Tear MMP-9 at 1 week did not differ between groups (P = .61).

The effect of cyclosporine on OSDI varied with preoperative TBUT (P for interaction = .009; Figure 4, Table A). In patients with preoperative TBUT of 3 seconds or less, OSDI rose from before surgery to 1 week by 6.0 points in the cyclosporine group and 25.0 points in the control group (baseline-adjusted difference −16.8 points, 95% CI: −27.2 to −6.3; P = .002). Averaged over the three visits, OSDI was 11.4 points lower with cyclosporine (95% CI: −20.2 to −2.6; P = .01). For each 1-second decrease in preoperative TBUT, the OSDI benefit of cyclosporine at 1 week increased by 4.4 points (95% CI: 1.0 to 7.8; P = .01).

**Figure 4.**
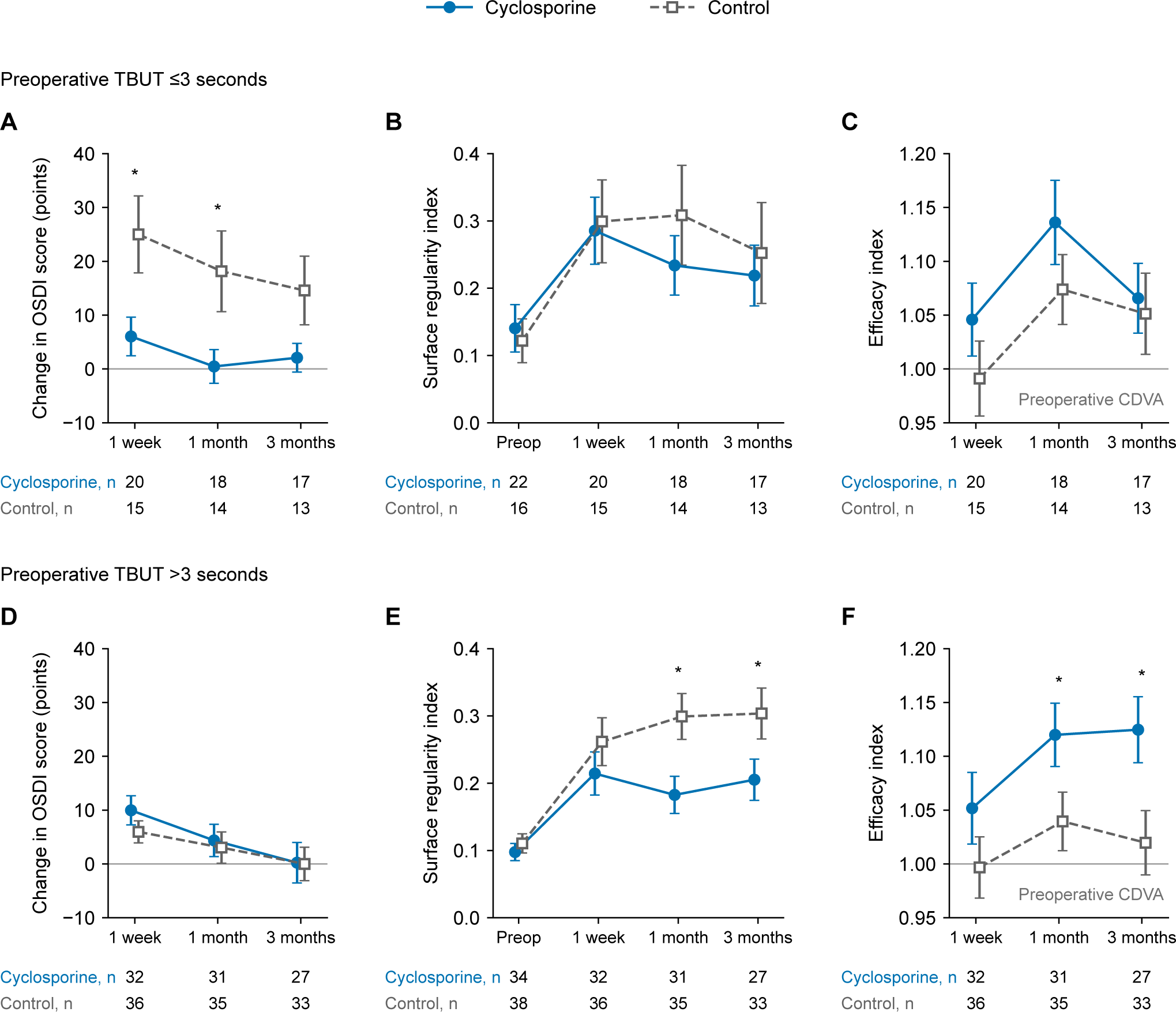
Course after keratorefractive lenticule extraction according to preoperative tear break-up time (TBUT). (A-C) Patients with preoperative TBUT of 3 seconds or less. (D-F) Patients with preoperative TBUT longer than 3 seconds. (A, D) Change from the preoperative value in Ocular Surface Disease Index (OSDI) score. (B, E) Surface regularity index. (C, F) Efficacy index; the horizontal line at 1.0 indicates preoperative corrected distance visual acuity (CDVA). Values are mean ± standard error. The numbers of eyes at each visit are given below each panel. *P < .05 between groups (mixed model for repeated measures in A, B, D, and E; Welch t test in C and F).

### Patients With a Stable Tear Film or No Dry Eye Symptoms Before Surgery

In patients with preoperative TBUT longer than 3 seconds, OSDI did not differ between groups (P = .33). In these patients, SRI averaged over the three visits was 0.088 lower with cyclosporine (95% CI: −0.162 to −0.015; P = .02), and the efficacy index was 1.12 versus 1.04 at 1 month (P = .049) and 1.12 versus 1.02 at 3 months (P = .02; Figure 4). In the 69 patients with a preoperative OSDI score below 13, OSDI likewise did not differ between groups (P = .85), SRI was 0.081 lower with cyclosporine (95% CI: −0.156 to −0.006; P = .03), and UDVA of 20/16 or better at 1 week was achieved in 61% versus 31% of eyes (difference 30 percentage points, 95% CI: 6 to 50; P = .02; Table A).

### Safety

Adverse events were recorded in 10 patients (18%) in the cyclosporine group and none in the control group. Nine patients reported ocular soreness, stinging, or dryness. One patient reported subjective decreased vision at 1 month, at which time UDVA was 20/16 (equal to preoperative CDVA). Intraocular pressure did not differ between groups at any visit (P ≥ .23), and no eye had a pressure above 21 mm Hg (Table B).

## DISCUSSION

After KLEx, the corneal surface in the control group remained less regular than before surgery throughout the 3 months of follow-up, and UDVA reached preoperative CDVA without exceeding it. With the addition of 0.05% cyclosporine A, the corneal surface was more regular and UDVA exceeded preoperative CDVA at 1 and 3 months; UDVA was also better than in the control group across the three visits. Patients with a stable preoperative tear film and those without preoperative dry eye symptoms also benefited. This is the first randomized trial to show that cyclosporine improves visual recovery and corneal surface regularity after KLEx.

Refractive surgery injures the ocular surface and causes dry eye and visual symptoms.^3^ In the control group, OSDI was higher than preoperatively at 1 week and 1 month and corneal staining was worse at 1 month; both had returned to preoperative levels by 3 months. TBUT and the Schirmer test did not change at any visit. SRI, in contrast, was higher than preoperatively at all three visits. Surface irregularity after KLEx therefore persists after postoperative symptom worsening has subsided and is not captured by routine tear film tests. Eyes with an irregular surface have reduced visual acuity,^15,16^ and over these 3 months UDVA in the control group reached preoperative CDVA but did not exceed it.

At 1 month, cyclosporine approximately halved the postoperative increase in SRI (0.09 vs 0.18). At the same visit, 78% of eyes in the cyclosporine group and 59% in the control group had UDVA of 20/16 or better. The proportion of eyes that reached 20/16 without recovery of the surface was similar in the two groups (47% and 49%), whereas the proportion that reached 20/16 with recovery of the surface was 31% with cyclosporine and 10% with control. The entire between-group difference in reaching 20/16 was therefore accounted for by eyes that also recovered preoperative surface regularity. Cyclosporine inhibits T-cell activation and ocular surface inflammation.^25,26^ With less inflammation, the corneal epithelium and tear film recover faster, which can explain the improvement in surface regularity. In patients with established dry eye after refractive surgery, cyclosporine also reduced corneal higher order aberrations.^27^ Cyclosporine thus hastens recovery of corneal surface regularity after KLEx.

Patients with preoperative TBUT longer than 3 seconds and those without preoperative dry eye symptoms had better surface regularity and visual acuity with cyclosporine despite no between-group difference in OSDI. Among patients without preoperative symptoms, the proportion reaching 20/16 or better at 1 week was nearly twice as high with cyclosporine (61% vs 31%). The benefit to the surface and to vision therefore does not depend on relief of dry eye symptoms. In patients with preoperative TBUT of 3 seconds or less, OSDI rose at 1 week by 25 points in the control group and 6 points in the cyclosporine group, a reduction of about three quarters in surgically induced symptom worsening, and the 11.4-point between-group difference averaged over the three visits exceeded the minimal clinically important difference for OSDI.^24^ The shorter the preoperative TBUT, the greater the symptomatic benefit. The symptomatic benefit of cyclosporine is thus concentrated in patients with an unstable tear film before surgery, whereas its benefits to the surface and to vision are seen across the cohort, including patients with a stable tear film and those without dry eye symptoms.

Previous studies of cyclosporine after KLEx evaluated its effect on dry eye.^10,20,28^ Randomized trials after LASIK and photorefractive keratectomy (PRK) compared UDVA and found it no better with cyclosporine.^17,18^ LASIK creates a corneal flap and PRK removes the corneal epithelium. Both injure the ocular surface more than KLEx does, and dry eye after LASIK is more severe and lasts longer than after KLEx.^2^ More severe surface injury with a longer recovery can explain why cyclosporine produced no visual difference after these two procedures. After KLEx the injury is milder and concentrated in the early postoperative period, and cyclosporine is sufficient to speed recovery of the surface during this period.

The slow early visual recovery after KLEx has been attributed to the laser and the lenticule interface. This trial shows that part of it arises from an ocular surface that has not yet recovered, and that this part can be improved with medication. Adding 0.05% cyclosporine A twice daily to standard therapy from the first postoperative day resulted in 18 additional eyes per 100 achieving UDVA of 20/16 or better at 1 month, and 20 additional eyes per 100 achieving this acuity together with recovery of preoperative surface regularity; about one in six patients reported ocular soreness, stinging, or dryness. Because this benefit does not depend on preoperative dry eye, the use of cyclosporine after KLEx need not be restricted to patients with dry eye. Patients with a short preoperative TBUT can also expect milder symptoms early after surgery.

This trial was conducted at a single center by one surgeon, with 3 months of follow-up; whether the benefit persists after treatment is stopped requires longer follow-up. The control group received standard postoperative therapy without placebo eye drops, and the topographic regularity indices were calculated automatically by the instrument. Visual outcomes were assessed with UDVA and corneal topography; future studies could add aberrometry and contrast sensitivity and repeat the trial at multiple centers. Whether other treatments directed at the ocular surface, treatment started before surgery, or different durations of treatment bring the same or a greater visual benefit also remains to be tested.

Recovery of the ocular surface after surgery is not only a matter of patient comfort; it is itself part of visual recovery. In the control group, UDVA reached preoperative CDVA within 3 months. With added cyclosporine, it exceeded preoperative CDVA at both 1 and 3 months. Adding cyclosporine after KLEx therefore does more than prevent and treat dry eye: it improves the visual outcome of the surgery itself. Management of the ocular surface after KLEx thereby moves from preventing and treating a complication to improving the visual outcome of the procedure.

## DECLARATIONS

### Ethics approval and consent to participate

This trial was approved by the Ethics Committee of Peking Union Medical College Hospital (approval No. I-24PJ0096) and adhered to the tenets of the Declaration of Helsinki. Written informed consent was obtained from all participants. The trial was prospectively registered at the Chinese Clinical Trial Registry (ChiCTR2400084341).

### Trial registration

Chinese Clinical Trial Registry, ChiCTR2400084341 (prospectively registered on May 14, 2024; https://www.chictr.org.cn/showproj.html?proj=229735).

### Author contributions

Hanyu Jiang contributed to study design, data curation, formal statistical analysis, visualization, and drafting of the manuscript. Ying Li and Yang Jiang conceived and supervised the study, performed clinical enrollment and surgical procedures, and critically revised the manuscript. All authors read and approved the final manuscript.

### Data and code availability

De-identified individual participant data and statistical analysis scripts supporting the findings of this study are available from the corresponding author (Yang Jiang) upon reasonable request, subject to institutional ethics approval.

### Use of artificial intelligence

Large language model tools were used to improve the language of the manuscript and to assist with writing analysis code. The authors reviewed, edited, and verified all output and take full responsibility for the content of this article.

## Supporting information

CONSORT 2010 Reporting Checklist

