## Supplementary Information (Supplemental Tables A-B and Supplemental Figures A-B) for "Effects of Topical 0.05% Cyclosporine A on Visual Recovery and Corneal Surface Regularity After Keratorefractive Lenticule Extraction: A Randomized Controlled Trial"

**Trial registration:** Chinese Clinical Trial Registry, ChiCTR2400084341 | **Correspondence:** liyingpumch@126.com; jiangyang99@pumch.cn


#### CONTENTS



| Item | Description | Pages |
| --- | --- | --- |
| **Table A** | Treatment Effects According to Preoperative Tear Film Stability and Symptoms | 2–8 |
| **Table B** | Intraocular Pressure and Adverse Events | 9–10 |
| **Figure A** | Flow of participants through the trial | 11 |
| **Figure B** | Standard graphs for refractive surgery at 3 months | 12 |

**Table A. Treatment Effects According to Preoperative Tear Film Stability and Symptoms**

**Treatment effects averaged over the three postoperative visits**

| Preoperative Subgroup | Cyclosporine, n | Control, n | Adjusted Difference (95% CI) | P | P for Interaction |
|---|---|---|---|---|---|
| **SRI** | | | | | |
| TBUT ≤3 s | 20 | 15 | −0.041 (−0.145 to 0.062) | .431 | .465 |
| TBUT >3 s | 32 | 36 | −0.088 (−0.162 to −0.015) | .019 | — |
| OSDI ≥13 | 21 | 16 | −0.055 (−0.154 to 0.045) | .277 | .673 |
| OSDI <13 | 31 | 35 | −0.081 (−0.156 to −0.006) | .034 | — |
| **UDVA (logMAR)** | | | | | |
| TBUT ≤3 s | 20 | 15 | −0.018 (−0.048 to 0.013) | .259 | .852 |
| TBUT >3 s | 32 | 36 | −0.021 (−0.043 to 0.001) | .058 | — |
| OSDI ≥13 | 21 | 16 | −0.020 (−0.051 to 0.011) | .201 | .996 |
| OSDI <13 | 31 | 35 | −0.020 (−0.042 to 0.002) | .078 | — |

Table A (continued)

| Preoperative Subgroup | Cyclosporine, n | Control, n | Adjusted Difference (95% CI) | P | P for Interaction |
| --- | ---: | ---: | ---: | ---: | ---: |
| **OSDI (points)** | | | | | |
| TBUT ≤3 s | 20 | 15 | −11.4 (−20.2 to −2.6) | .011 | .009 |
| TBUT >3 s | 32 | 36 | 3.0 (−3.2 to 9.3) | .333 | — |
| OSDI ≥13 | 21 | 16 | −2.8 (−11.7 to 6.0) | .528 | .693 |
| OSDI <13 | 31 | 35 | −0.6 (−7.2 to 6.0) | .852 | — |

Differences are cyclosporine minus control from baseline-adjusted mixed models for repeated measures, averaged equally over 1 week, 1 month, and 3 months. Negative differences favor cyclosporine for all three outcomes.

n is the number of patients contributing to the subgroup model. TBUT and OSDI define separate classifications of the same cohort. An OSDI score below 13 defines absence of preoperative dry eye symptoms.

P for interaction is shown once for each pair of strata and compares the treatment effects between those strata.

CI = confidence interval; logMAR = logarithm of the minimum angle of resolution; OSDI = Ocular Surface Disease Index; SRI = surface regularity index; TBUT = tear break-up time; UDVA = uncorrected distance visual acuity.

Table A (continued)

#### Change in OSDI according to preoperative TBUT

| | Cyclosporine | Control | Adjusted Difference | |
|---|---:|---:|---:|---:|
| **Visit** | **Mean ± SD (n)** | **Mean ± SD (n)** | **(95% CI)** | **P** |
| **TBUT ≤3 s** | | | | |
| 1 week | 6.0 ± 16.1 (n = 20) | 25.0 ± 27.7 (n = 15) | −16.8 (−27.2 to −6.3) | .002 |
| 1 month | 0.5 ± 13.3 (n = 18) | 18.2 ± 28.1 (n = 14) | −12.8 (−22.8 to −2.8) | .013 |
| 3 months | 2.1 ± 11.0 (n = 17) | 14.6 ± 23.0 (n = 13) | −4.7 (−14.4 to 5.0) | .335 |
| **TBUT >3 s** | | | | |
| 1 week | 10.0 ± 15.3 (n = 32) | 6.0 ± 12.3 (n = 36) | 5.3 (−2.1 to 12.7) | .158 |
| 1 month | 4.4 ± 16.7 (n = 31) | 3.0 ± 17.2 (n = 35) | 2.9 (−4.1 to 10.0) | .408 |
| 3 months | 0.2 ± 19.6 (n = 27) | 0.0 ± 17.8 (n = 33) | 0.9 (−5.9 to 7.7) | .795 |

Group values are the within-patient postoperative minus preoperative change in OSDI, with SD and available paired n. Positive changes indicate worse symptoms.

Adjusted differences and P values are from the baseline-adjusted subgroup repeated-measures model and are cyclosporine minus control. The adjusted differences need not equal the differences between the displayed observed change means.

CI = confidence interval; OSDI = Ocular Surface Disease Index; SD = standard deviation; TBUT = tear break-up time.

Table A (continued)

#### Efficacy index according to preoperative TBUT

| | Cyclosporine | Control | | |
|---|---|---|---|---|
| **Visit** | **Mean ± SD (n)** | **Mean ± SD (n)** | **Difference (95% CI)** | **P** |
| **TBUT ≤3 s** | | | | |
| 1 week | 1.05 ± 0.15 (n = 20) | 0.99 ± 0.13 (n = 15) | 0.055 (−0.044 to 0.154) | .268 |
| 1 month | 1.14 ± 0.17 (n = 18) | 1.07 ± 0.12 (n = 14) | 0.062 (−0.042 to 0.166) | .230 |
| 3 months | 1.07 ± 0.13 (n = 17) | 1.05 ± 0.14 (n = 13) | 0.014 (−0.088 to 0.117) | .774 |
| **TBUT >3 s** | | | | |
| 1 week | 1.05 ± 0.19 (n = 32) | 1.00 ± 0.17 (n = 36) | 0.055 (−0.033 to 0.143) | .214 |
| 1 month | 1.12 ± 0.16 (n = 31) | 1.04 ± 0.16 (n = 35) | 0.080 (0.0003 to 0.160) | .049 |
| 3 months | 1.12 ± 0.16 (n = 27) | 1.02 ± 0.17 (n = 33) | 0.105 (0.019 to 0.191) | .017 |

The efficacy index is postoperative decimal UDVA divided by preoperative decimal CDVA. Group values are mean ± SD with available paired n.

Differences are cyclosporine minus control, with 95% CIs and P values from Welch t tests. Higher values favor cyclosporine.

CDVA = corrected distance visual acuity; CI = confidence interval; SD = standard deviation; TBUT = tear break-up time; UDVA = uncorrected distance visual acuity.

#### UDVA of 20/16 or better in patients with preoperative OSDI <13

| Visit | Cyclosporine No./Total (%) | Control No./Total (%) | Difference, Percentage Points (95% CI) | P |
|---|---:|---:|---:|---:|
| 1 week | 19/31 (61.3) | 11/35 (31.4) | 29.9 (5.8 to 49.6) | .015 |
| 1 month | 23/28 (82.1) | 21/33 (63.6) | 18.5 (−4.2 to 38.2) | .108 |
| 3 months | 18/26 (69.2) | 14/31 (45.2) | 24.1 (−1.6 to 45.5) | .068 |

Values are number of eyes/total (%). Recorded decimal UDVA ≥1.2 corresponds approximately to 20/16. Denominators are patients with observed visual acuity and a preoperative OSDI score below 13.

Differences are cyclosporine minus control in percentage points, with Newcombe 95% CIs. P values are from Pearson chi-square tests.

CI = confidence interval; OSDI = Ocular Surface Disease Index; UDVA = uncorrected distance visual acuity.

Table A (continued)

**Treatment interaction with continuous preoperative TBUT**

| Visit | Change in Treatment Difference per 1-Second Increase in Preoperative TBUT (95% CI) | P for Interaction |
| --- | --- | --- |
| **SRI** | | |
| 1 week | −0.008 (−0.052 to 0.036) | .711 |
| 1 month | −0.010 (−0.051 to 0.031) | .624 |
| 3 months | −0.032 (−0.081 to 0.016) | .191 |
| Across visits | −0.017 (−0.049 to 0.016) | .308 |
| **UDVA (logMAR)** | | |
| 1 week | −0.003 (−0.016 to 0.011) | .676 |
| 1 month | 0.001 (−0.012 to 0.013) | .932 |
| 3 months | −0.003 (−0.015 to 0.009) | .627 |
| Across visits | −0.002 (−0.011 to 0.008) | .725 |

Table A (continued)

| **Visit** | **Change in Treatment Difference per 1-Second Increase in Preoperative TBUT (95% CI)** | **P for Interaction** |
| --- | ---: | ---: |
| **OSDI (points)** | | |
| 1 week | 4.4 (1.0 to 7.8) | .011 |
| 1 month | 3.3 (0.2 to 6.4) | .037 |
| 3 months | 0.5 (−2.6 to 3.6) | .736 |
| Across visits | 2.7 (−0.04 to 5.5) | .054 |

Coefficients show the change in the cyclosporine-minus-control treatment difference for each 1-second increase in preoperative TBUT. All models included 103 patients and adjusted for the corresponding preoperative outcome.

Across visits is the equally weighted mean over the three postoperative visits. At 1 week, the positive OSDI coefficient means that the symptom benefit increases by 4.4 points for each 1-second decrease in preoperative TBUT.

CI = confidence interval; logMAR = logarithm of the minimum angle of resolution; OSDI = Ocular Surface Disease Index; SRI = surface regularity index; TBUT = tear break-up time; UDVA = uncorrected distance visual acuity.

### Table B. Intraocular Pressure and Adverse Events

#### Intraocular Pressure at Each Postoperative Visit

| Visit | Cyclosporine | Control | Difference (95% CI) | P |
|---|---:|---:|---:|---:|
| 1 week | 13.8 ± 1.9 | 13.8 ± 1.8 | −0.01 (−0.74 to 0.72) | .976 |
| 1 month | 12.7 ± 1.4 | 13.1 ± 1.9 | −0.40 (−1.05 to 0.26) | .231 |
| 3 months | 12.5 ± 1.4 | 12.6 ± 1.7 | −0.04 (−0.70 to 0.62) | .901 |

Values are mean ± SD in mm Hg. Differences are cyclosporine minus control from Welch t tests. Numbers of eyes were 52/51, 49/49, and 44/46 at 1 week, 1 month, and 3 months, respectively.

#### Adverse Events and Postoperative IOP Elevation

| Event | Cyclosporine<br>No./Total (%) | Control<br>No./Total (%) |
|---|---:|---:|
| **Recorded adverse events** | | |
| Any recorded adverse event | 10/56 (17.9) | 0/54 (0.0) |
| Ocular irritation | 9/56 (16.1) | 0/54 (0.0) |
| Reported decrease in vision | 1/56 (1.8) | 0/54 (0.0) |

Table B (continued)

| | **Cyclosporine** | **Control** |
|---|---:|---:|
| **Event** | **No./Total (%)** | **No./Total (%)** |
| **IOP elevation at any postoperative visit** | | |
| IOP >21 mm Hg | 0/52 (0.0) | 0/51 (0.0) |
| IOP increase ≥10 mm Hg | 0/52 (0.0) | 0/51 (0.0) |

Adverse events use randomized denominators and count each patient once per category. Ocular irritation includes soreness, stinging, or dryness. The patient reporting decreased vision at 1 month had UDVA of 20/16.

IOP-elevation denominators are patients with at least one postoperative IOP measurement. The ≥10-mm Hg criterion is the increase from the preoperative value.

CI = confidence interval; IOP = intraocular pressure; SD = standard deviation; UDVA = uncorrected distance visual acuity.

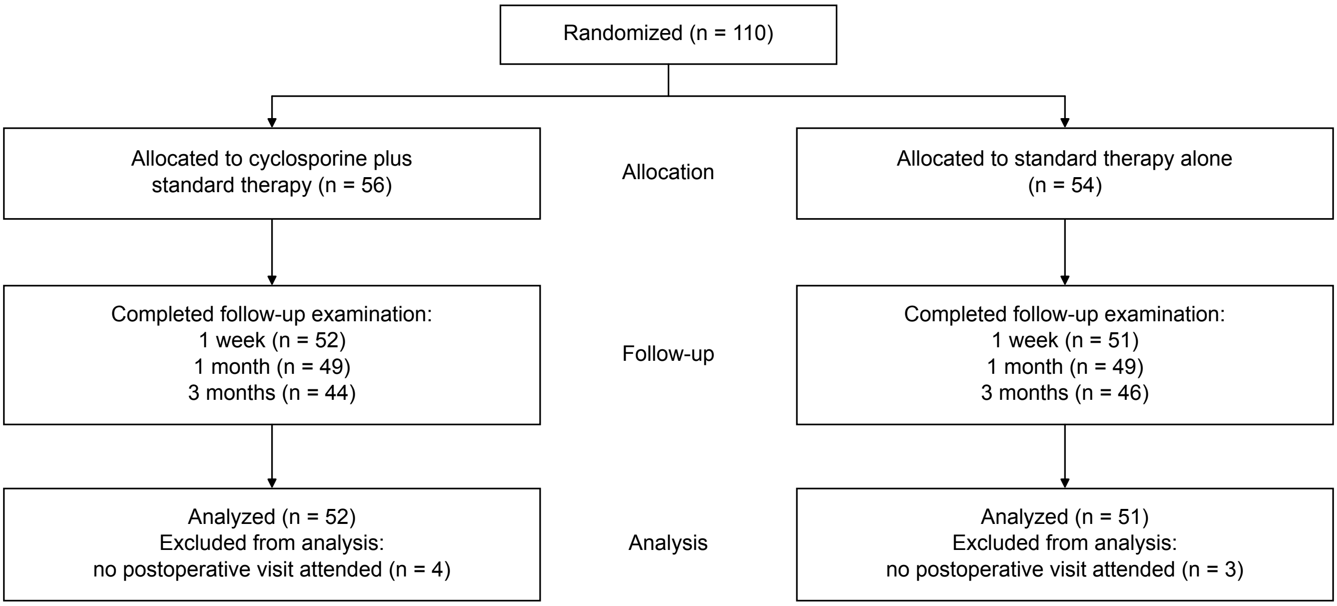


**Supplemental Figure A.** Flow of participants through the trial.

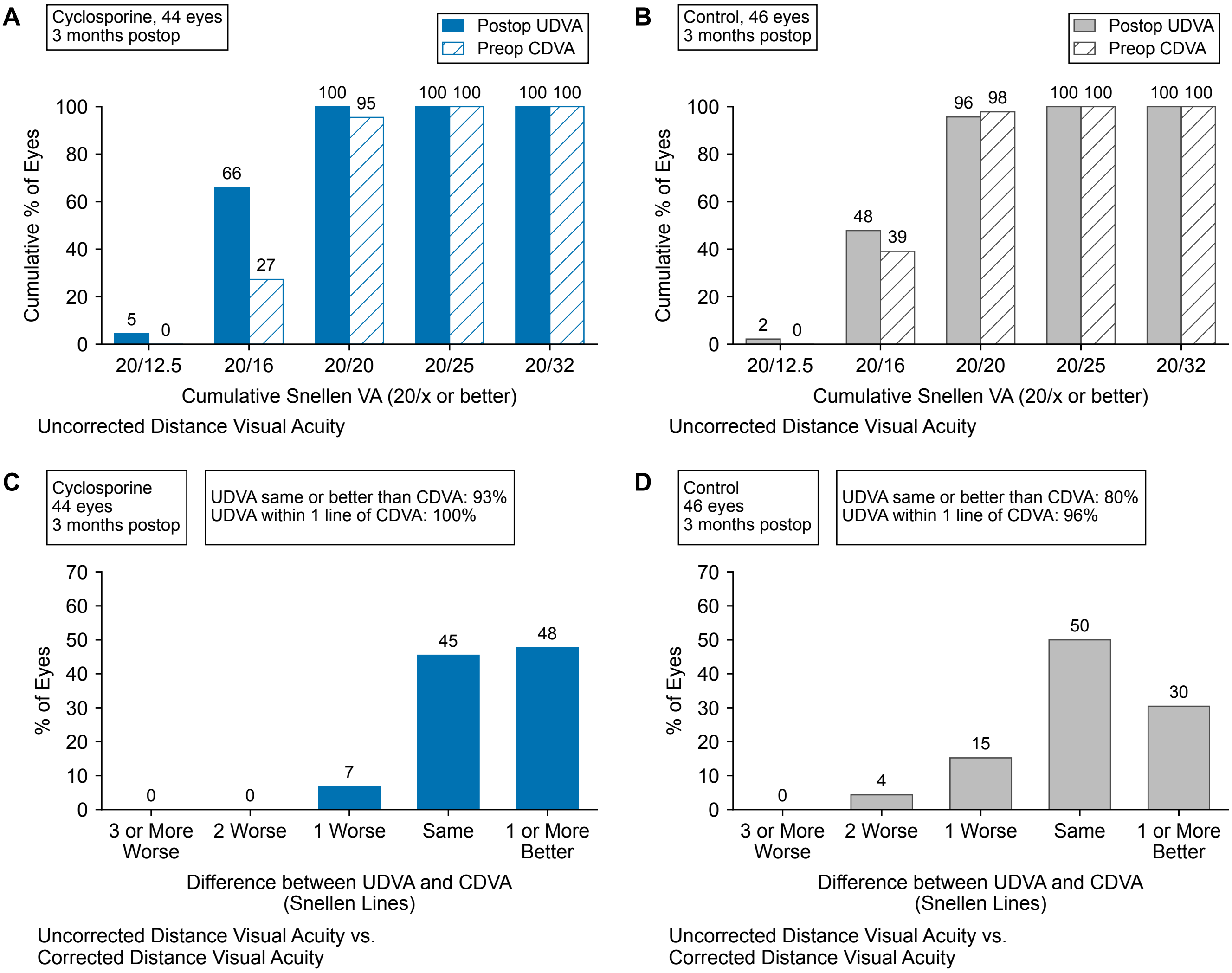


**Supplemental Figure B.** Standard graphs for refractive surgery at 3 months. (A, B) Cumulative postoperative uncorrected distance visual acuity (UDVA) and preoperative corrected distance visual acuity (CDVA) in the (A) cyclosporine and (B) control groups. (C, D) Difference between postoperative UDVA and preoperative CDVA in Snellen lines in the (C) cyclosporine and (D) control groups.
