## Supplementary material for "Effects of Topical 0.05% Cyclosporine A on Visual Recovery and Corneal Surface Regularity After Keratorefractive Lenticule Extraction: A Randomized Controlled Trial": CONSORT 2010 Reporting Checklist

### CONSORT 2010 Checklist of Information to Include When Reporting a Randomised Trial

| Section / Topic | Item No. | Checklist item | Reported on page / section |
| --- | --- | --- | --- |
| **Title and abstract** | | | |
| Title and abstract | 1a | Identification as a randomised trial in the title | Title page, p. 1 |
| Title and abstract | 1b | Structured summary of trial design, methods, results, and conclusions | Abstract, p. 1 |
| **Introduction** | | | |
| Background and objectives | 2a | Scientific background and explanation of rationale | Introduction, p. 2 |
| Background and objectives | 2b | Specific objectives or hypotheses | Introduction (final paragraph), p. 2 |
| **Methods** | | | |
| Trial design | 3a | Description of trial design (such as parallel, factorial) including allocation ratio | Methods (Study Design and Participants), p. 2 |
| Trial design | 3b | Important changes to methods after trial commencement, with reasons | Not applicable (no changes after commencement) |
| Participants | 4a | Eligibility criteria for participants | Methods (Study Design and Participants), p. 2 |
| Participants | 4b | Settings and locations where the data were collected | Title page, p. 1; Methods (Study Design and Participants), p. 2 |
| Interventions | 5 | The interventions for each group with sufficient details to allow replication, including how and when they were actually administered | Methods (Surgery and Postoperative Treatment), p. 3 |
| Outcomes | 6a | Completely defined pre-specified primary and secondary outcome measures, including how and when they were assessed | Methods (Examinations and Outcome Measures), p. 3 |
| Outcomes | 6b | Any changes to trial outcomes after the trial commenced, with reasons | Methods (Examinations and Outcome Measures), p. 3; tear MMP-9 analyzed at 1 week; visual and topographic outcomes analyzed alongside dry eye measures |
| Sample size | 7a | How sample size was determined | Total randomized sample (n = 110; 103 analyzed) reported in Results (Participants, p. 4); formal sample size calculation not reported in manuscript (prospective registry ChiCTR2400084341) |

| Section / Topic | Item No. | Checklist item | Reported on page / section |
| --- | --- | --- | --- |
| Sample size | 7b | When applicable, explanation of any interim analyses and stopping guidelines | Not applicable (no interim analyses) |
| Randomisation: sequence generation | 8a | Method used to generate the random allocation sequence | Methods (Study Design and Participants), p. 2 (computer-generated random number table) |
| Randomisation: sequence generation | 8b | Type of randomisation; details of any restriction (such as blocking and block size) | Methods (Study Design and Participants), p. 2 (simple random number table) |
| Allocation concealment | 9 | Mechanism used to implement the random allocation sequence, describing any steps taken to conceal the sequence until interventions were assigned | Not reported in manuscript (open-label comparison against standard postoperative therapy) |
| Implementation | 10 | Who generated the random allocation sequence, who enrolled participants, and who assigned participants to interventions | Methods (Study Design and Participants; Surgery and Postoperative Treatment), pp. 2-3 |
| Blinding | 11a | If done, who was blinded after assignment to interventions and how | Not applicable (open-label; control group received standard postoperative therapy without placebo eye drops; topographic indices calculated automatically by the instrument; Discussion, p. 7) |
| Blinding | 11b | If relevant, description of the similarity of interventions | Not applicable (no placebo control) |
| Statistical methods | 12a | Statistical methods used to compare groups for primary and secondary outcomes | Methods (Statistical Analysis), p. 3 |
| Statistical methods | 12b | Methods for additional analyses, such as subgroup analyses and adjusted analyses | Methods (Statistical Analysis), p. 3; Supplemental Table A (Supplementary Information, pp. 2-8) |
| **Results** | | | |
| Participant flow | 13a | For each group, the numbers of participants who were randomly assigned, received intended treatment, and were analysed for the primary outcome | Results (Participants), p. 4; Supplemental Figure A (Supplementary Information, p. 11) |
| Participant flow | 13b | For each group, losses and exclusions after randomisation, together with reasons | Results (Participants), p. 4; Supplemental Figure A (Supplementary Information, p. 11) |
| Recruitment | 14a | Dates defining the periods of recruitment and follow-up | Methods (Study Design and Participants), p. 2 (May 2024 to April 2026; 3-month follow-up) |
| Recruitment | 14b | Why the trial ended or was stopped | Not applicable (completed planned follow-up) |
| Baseline data | 15 | A table showing baseline demographic and clinical characteristics for each group | Table 1, p. 10 |
| Numbers analysed | 16 | For each group, number of participants (denominator) included in each analysis and whether the analysis was by original assigned groups | Methods (Statistical Analysis), p. 3; Results (Participants), p. 4; Tables 2-4, pp. 11-19 |

| Section / Topic | Item No. | Checklist item | Reported on page / section |
| --- | --- | --- | --- |
| Outcomes and estimation | 17a | For each primary and secondary outcome, results for each group, and the estimated effect size and its precision (such as 95% confidence interval) | Results, pp. 4-5; Tables 2-4, pp. 11-19; Figures 1-4, pp. 20-23 |
| Outcomes and estimation | 17b | For binary outcomes, presentation of both absolute and relative effect sizes is recommended | Results (Corneal Surface Regularity; Visual Acuity), p. 4; Table 4, pp. 18-19 (proportions and absolute percentage-point differences with Newcombe 95% CIs) |
| Ancillary analyses | 18 | Results of any other analyses performed, including subgroup analyses and adjusted analyses, distinguishing pre-specified from exploratory | Results (Dry Eye Symptoms and Tear Film; Stable Tear Film/No Dry Eye Symptoms), p. 5; Figure 4, p. 23; Supplemental Table A (Supplementary Information, pp. 2-8) |
| Harms | 19 | All important harms or unintended effects in each group | Results (Safety), p. 5; Supplemental Table B (Supplementary Information, pp. 9-10) |
| **Discussion** | | | |
| Limitations | 20 | Trial limitations, addressing sources of potential bias, imprecision, and, if relevant, multiplicity of analyses | Discussion (penultimate paragraph), p. 7 |
| Generalisability | 21 | Generalisability (external validity, applicability) of the trial findings | Discussion, pp. 5-7 |
| Interpretation | 22 | Interpretation consistent with results, balancing benefits and harms, and considering other relevant evidence | Discussion, pp. 5-7 |
| **Other information** | | | |
| Registration | 23 | Registration number and name of trial registry | Title page, p. 1; Methods, p. 2; Declarations, p. 7 (ChiCTR2400084341) |
| Protocol | 24 | Where the full trial protocol can be accessed, if available | Declarations (Trial registration; Data and code availability), p. 7 (registry record at https://www.chictr.org.cn/showproj.html?proj=229735; full protocol available upon request) |
| Funding | 25 | Sources of funding and other support, role of funders | Declarations (Funding), p. 7 |

Page numbers refer to *Jiang_2026_Manuscript.pdf* unless noted as *Supplementary Information* (*Jiang_2026_Supplementary_Information.pdf*).
